# Replant or revise? A decision tree cost-utility analysis of traumatic digital amputation for Colombia

**DOI:** 10.64898/2026.12.29.26371671

**Authors:** Natalia A. Delgado Quiroz, Jorge I. Herrera Rincón, Marianurys Daza Ramírez, María P. Hernández Morales

## Abstract

**Background:** Economic evidence on digital replantation comes from high-income countries. We estimated its cost-utility compared with revision amputation in Colombia.

**Methods:** A lifetime decision tree with 5% discounting and age-adjusted utilities compared both strategies from the perspectives of the health system, the occupational risk insurer and society. Costs came from 2026 Colombian tariffs, and utilities from a multicentre cohort in the USA and Asia. Four patterns of digital amputation were analysed at a threshold of 26.1 million Colombian pesos per quality-adjusted life year (QALY), and transfer from hospitals without microsurgery was modelled.

**Results:** The cost per QALY gained was 11.5 million pesos for multiple fingers with the thumb spared, 13.6 million with the thumb included, 39.5 million for an isolated thumb and 55.2 million for a single long finger, with probabilities of being cost-effective of 84%, 61%, 40% and 27%. For multiple fingers, the result withstood replant survival of 39% and 46%, but required the utility gain to last 20 to 25 years. Utilities accounted for more than 90% of the value of information. Complete loss of the thumb was equivalent to a 17.5% loss of work capacity, more than losing two and a half fingers. Transfer was cost-effective within the city and by road, but not by air from the most remote regions.

**Conclusions:** In Colombia, replantation of multiple fingers is cost-effective if its functional benefit is durable, and it justifies transfer by road. Replantation of a single long finger is not. Thumb preservation should be a clinical priority: its replantation should be attempted whenever technically feasible, although it was not cost-effective with generic utilities that underestimate its value.

## Introduction

Traumatic finger amputation is the most common amputation injury and mainly affects working-age adults [1]. When the amputated part is replantable, the surgeon chooses between microsurgical replantation and revision amputation. Replantation of the thumb, of multiple fingers and in children is widely accepted, but the replantation of a single finger remains debated. The thumb deserves separate consideration: opposition and pinch depend on it, and the Colombian rating manual assigns it 40% of hand function [2]. A meta-analysis of 12 retrospective cohorts found better patient-reported outcomes after thumb replantation, with low certainty, and a small advantage of very low certainty and doubtful clinical relevance after single-finger replantation [3]. Almost 88% of the patients in that meta-analysis were from Asian populations. Outcomes after single-finger replantation proximal to the flexor digitorum superficialis insertion have improved [4], and practice differs by region: for the same distal phalangeal amputation, 67% of microsurgeons in Central and South America chose replantation compared with 21% in North America [5].

Replantation consumes more resources than revision amputation. It requires long operating times, microsurgical staff, inpatient monitoring and prolonged hand therapy. Two economic evaluations from the USA addressed this trade-off. Sears et al. [6] estimated an incremental cost-effectiveness ratio of 136,400 US dollars per quality-adjusted life year (QALY) for single-finger replantation and less than 30,000 dollars for three- or four-finger injuries. Using the multicentre FRANCHISE cohort, Yoon et al. [1] reported ratios between 18,388 and 99,157 dollars per QALY, depending on the injury pattern, against a threshold of 100,000 dollars.

These results cannot be transferred directly to middle-income countries. In Colombia, the cost-effectiveness threshold estimated from the opportunity cost of the health system is 17 million Colombian pesos (COP) per QALY at 2019 prices [7]. Unit costs, labour markets and access to microsurgery, which is concentrated in a few cities, also differ. The American evaluations also valued time off work with American wages and did not consider who pays for it. Most of these injuries occur at work, and in Colombia the occupational risk insurer pays for care, for sick leave at full income and for compensation proportional to the loss of work capacity, so the payer bears costs that do not exist in the American models. No previous evaluation has included these costs or modelled access, that is, the chance that a patient transferred from a hospital without microsurgery arrives in time for replantation.

The aim of this study was to estimate the cost-utility of digital replantation compared with revision amputation in adults in Colombia for different injury patterns. Secondary aims were to estimate it from the occupational risk insurer’s perspective, to evaluate transfer to a referral centre and to identify which parameters would be most valuable to measure in future research.

## Materials and methods

### Study design and reporting

Ethics statement: This model-based economic evaluation used only published aggregate data, publicly available tariffs and national regulations. No patients, patient records or individual data were involved, and approval by an ethics committee was not required. We performed a model-based cost-utility analysis that adapted published clinical and utility data to the Colombian setting, following good-practice recommendations on the transferability of economic evaluations [8]. The reference case followed the methodological manual of the Colombian Health Technology Assessment Institute [9], and the report follows the CHEERS 2022 statement (S1 Table [10]). No health economic analysis plan was registered. The study used only published aggregate data, public tariffs and legal regulations. Patients and the public were not involved in its design or conduct.

### Population and injury patterns

The target population was adults with a complete, technically replantable traumatic amputation of one or more fingers between the metacarpophalangeal and distal interphalangeal joints (interphalangeal joint in the thumb). The reference case assumed amputation at the proximal interphalangeal joint for fingers and at the interphalangeal joint for the thumb. The reference patient was a 40-year-old man injured at work with a saw or machine, in the dominant hand. Forty years was chosen as a working-age reference; the FRANCHISE cohort had a mean age of 46.7 years [1], and ages of 25, 46.7 and 60 years were tested. Crush injuries with destruction of the amputated part, extensive avulsions, blast injuries, including those from fireworks, and children were excluded. Because economic results vary by injury pattern [1,6], four patterns were analysed separately: a single finger (index, middle, ring or little finger); an isolated thumb; multiple fingers with the thumb spared (two or more fingers amputated and the thumb preserved); and multiple fingers including the thumb (the thumb and at least one other finger).

### Strategies

We compared three strategies. In revision amputation, the stump was closed at the receiving hospital. In replantation, the operation was done at a unit with microsurgery available on arrival. In the transfer strategy, the patient presented to a hospital without microsurgery and was referred; if the patient arrived in time with a replantable part, the replantation pathway followed, and otherwise revision amputation was performed and transfer costs were added. Replantation and revision amputation were compared for patients at a microsurgical unit, and transfer and local revision were compared for patients at a hospital without microsurgery.

### Model structure

A decision tree represented the first year after injury (Fig 1). After revision amputation, the stump healed or required a secondary revision. After replantation, the replant survived without further surgery, survived with secondary surgery (neuroma excision, vascular re-exploration, bone or tendon surgery, or minor revision) or failed and was followed by revision amputation. From the end of the first year, each end state kept its utility until death; no costs were assumed after the first year. Utilities were adjusted for age by multiplying them by the ratio of the expected general-population EQ-5D at each age to that at the age of injury [11], because the Colombian EQ-5D-5L population norms only include adults aged 18 to 64 years [12], whereas the model requires values over the patient’s lifetime. Background mortality was represented by a remaining life expectancy of 37 years, consistent with the national projections for men [13], and neither strategy was assumed to change mortality. FRANCHISE measured utilities at least 1 year after surgery, and its authors also assumed that health states were stable thereafter [1]. A Markov structure was not used because there are no data on transitions between functional states after the first year; instead, the decline of the benefit over time was explored by letting the utility gain fall linearly to zero.

**Fig 1.**
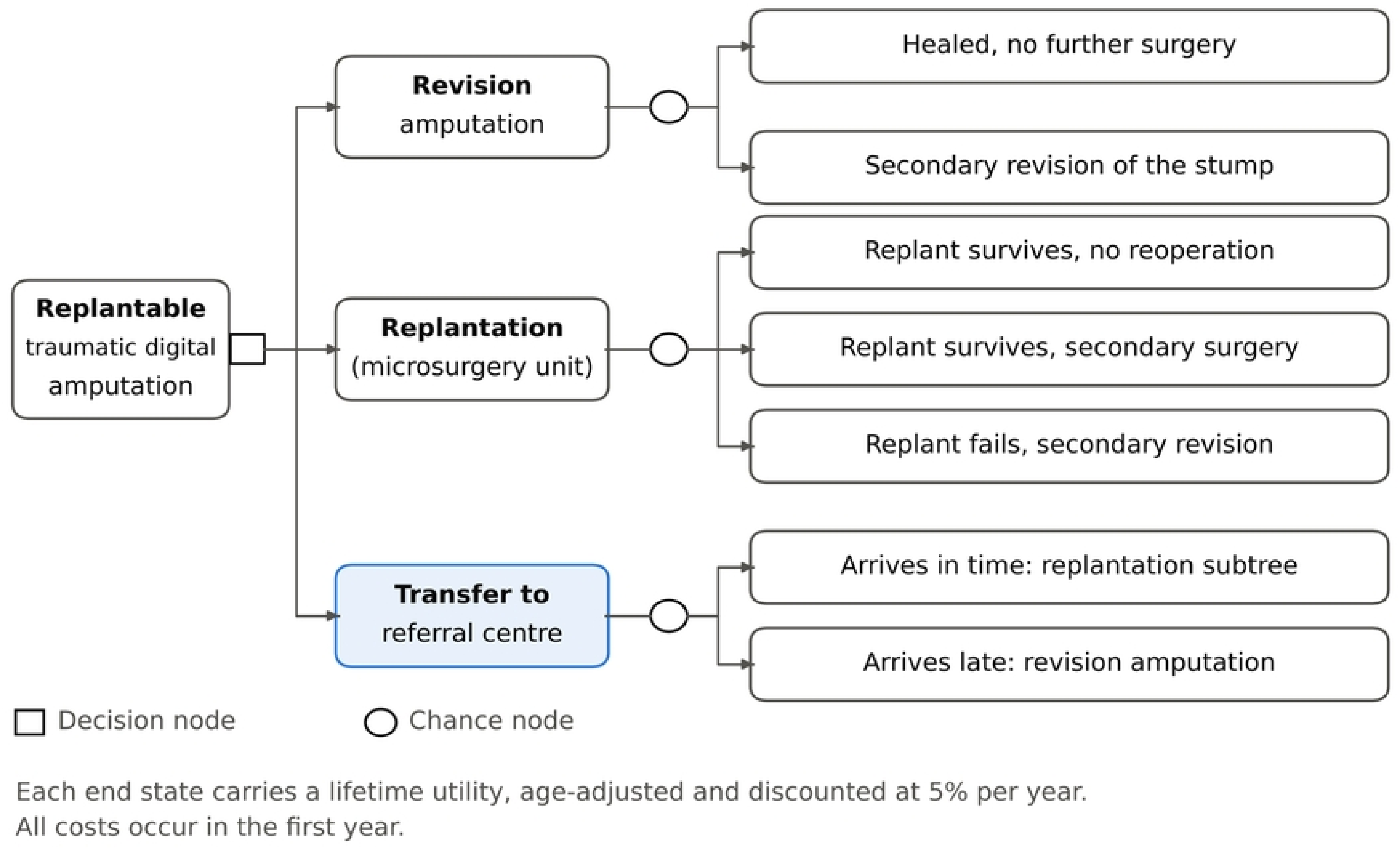
Structure of the decision tree for the first year after injury. The square is the decision node and circles are chance nodes. The same tree was applied separately to each injury pattern.

### Clinical inputs and utilities

The probability of replant survival was 85.3%, taken from a meta-analysis of 12 cohorts [3]. Because survival is lower after avulsion or crush, mechanisms that are common in Colombia, we tested scenarios of 80%, the value reported in a series with 29% avulsions and 39% crush injuries [14], 70% and 65%, and calculated the lowest survival at which replantation remained cost-effective. These scenarios are sensitivity analyses: the series included mechanisms excluded from the target population and is not directly representative of it. The probabilities of reoperation after each strategy came from the FRANCHISE model inputs [1]. The probability of vascular compromise followed by successful salvage was checked against a systematic review [15]. Utilities for each injury pattern and treatment were taken from FRANCHISE, in which they were derived with a preference-based algorithm from SF-36 (version 2) responses collected at least 1 year after surgery in 257 patients from 19 centres in the USA and Asia [1]. In that cohort, the differences between strategies were not statistically significant, and for a single finger, replanted patients and those treated by revision amputation differed in baseline characteristics, suggesting confounding: the utility difference may reflect differences between populations or centres rather than the effect of treatment alone [1]. The model depends on the difference in utility between strategies rather than on its absolute level, because an equal shift in both utilities changes the QALYs of each strategy but hardly the incremental results. Utilities after EQ-5D assessment in a Swedish replantation cohort, with a median of 0.824 [16], were used to check face validity. A failed replant was assigned the utility of revision amputation. Utilities were transferred without adjustment because no utilities after digital amputation have been measured in Latin America; the size and the duration of the utility gain were therefore treated as key uncertainties. Reoperations after replantation other than vascular re-exploration were applied only to surviving replants, so that survival and reoperation do not overlap. A common survival probability was used for all patterns because pooled survival by pattern was not available. Inputs were identified through targeted PubMed searches in November 2026, combining terms for digital replantation or revision amputation with survival, complications, utilities, costs or cost-effectiveness. Sources were selected in this order of priority: meta-analyses, multicentre cohorts, single-centre series and assumptions; costs and compensation came from current national regulations. Table 1 lists all inputs, and S4 Table gives the parameters of every distribution.

**Table 1.**
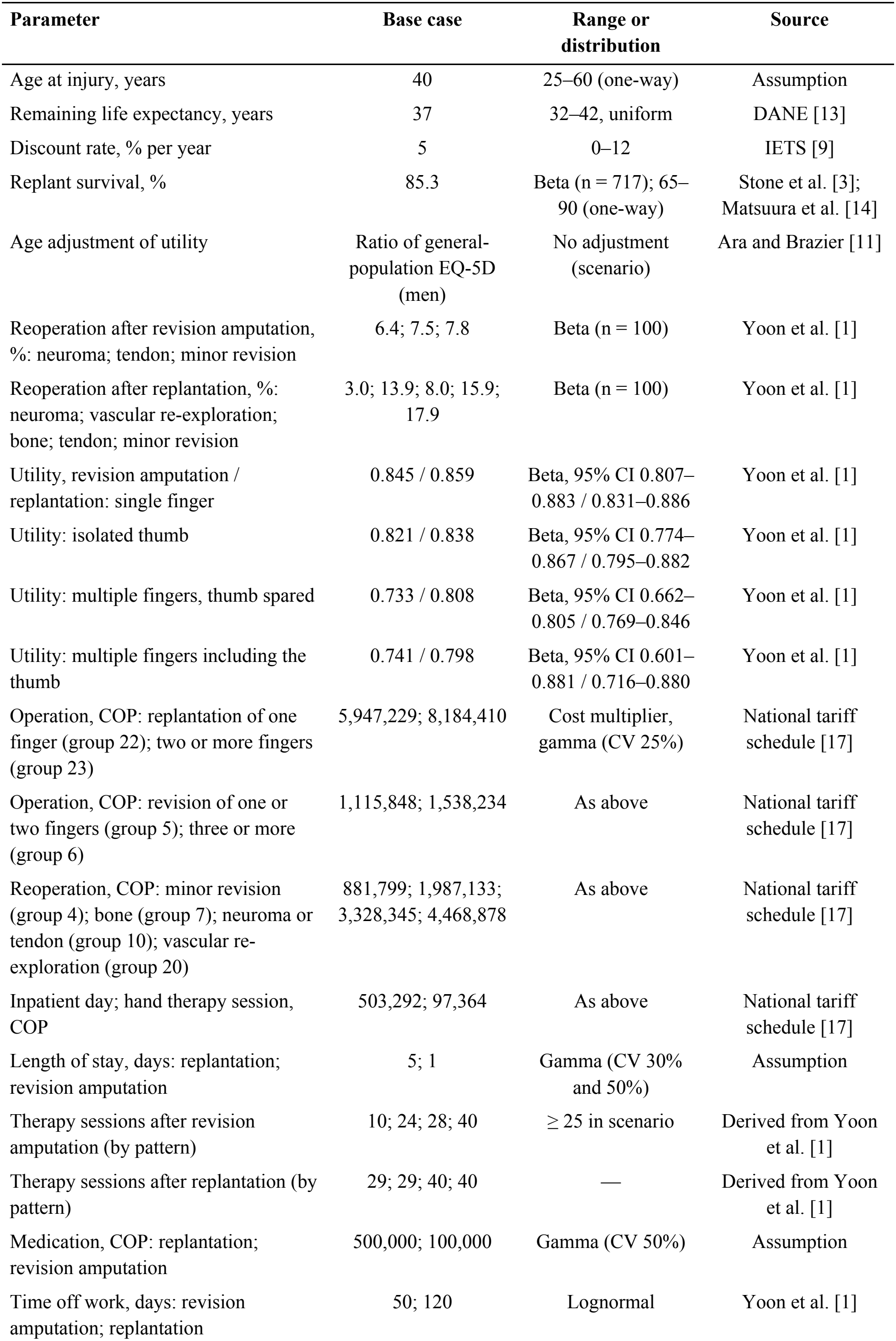
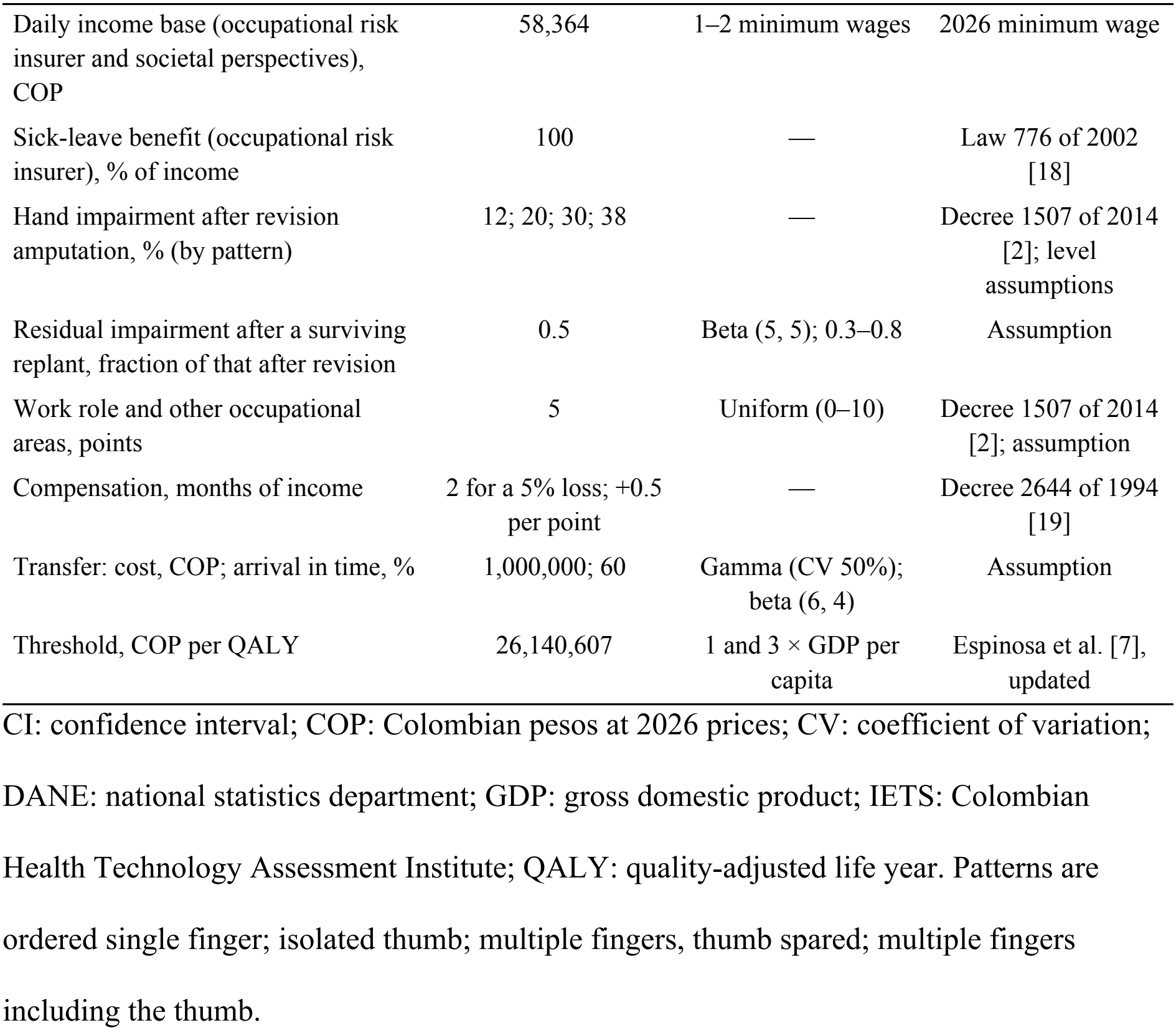
Model inputs.

### Perspectives and costs

The base case took the perspective of the healthcare payer: the national health insurance system for non-occupational injuries and the occupational risk insurer for work injuries. Each operation was costed as the surgeon, anaesthetist and assistant fees, theatre charges and materials of its surgical group in the national tariff schedule [17], converted to 2026 prices with the Basic Value Unit of 12,110 COP [20,21]. Replantation of one finger and of two or more fingers fall in surgical groups 22 and 23, and revision amputation of one or two fingers and of three or more fingers in groups five and six. Inpatient days and hand therapy sessions were valued with the same schedule. Length of stay (five days after replantation and one day after revision amputation) and medication costs were assumptions, and the number of therapy sessions was derived from the therapy costs in the FRANCHISE inputs [1]; all were tested over wide ranges. Costs included the index operation (surgical fees, theatre and materials), inpatient days, medication, hand therapy and reoperations; emergency care and transport to the first hospital were excluded because they are the same in both strategies. Each reoperation was costed as a separate procedure, so no resource was counted twice. S2 Table details the construction of every unit cost and the resources of each reoperation. Because contracts between insurers and providers are usually agreed below the schedule tariffs, discounts of 20% and 30% were also tested.

As a secondary analysis, we took the perspective of the occupational risk insurer, which adds to healthcare the sick-leave benefit, equal to 100% of the contribution income [18], and compensation for permanent partial disability. Time off work was 50 days after revision amputation and 120 days after replantation [1], consistent with a mean of 49 days after finger amputations in a Mexican cohort [22], and the income base was the 2026 minimum wage. In the societal perspective, time off work was valued as lost productivity and compensation was excluded as a transfer payment. Transfer was assumed to cost 1 million COP, the order of a ground ambulance transfer, with 60% of patients arriving in time; arriving in time meant reaching the referral centre with a replantable part within the ischaemia window, after any administrative delay.

### Loss of work capacity

Loss of work capacity was estimated with the current national rating manual [2]. Hand impairment after revision amputation was calculated with the manual’s relative value of each digit (thumb 40%, index and middle 20% each, ring and little 10% each), assuming amputation at the proximal interphalangeal joint for fingers (80% of the digit) and at the interphalangeal joint for the thumb (50%), with 2.5 fingers when the thumb was spared and the thumb plus 1.5 fingers when it was included. Hand impairment was converted to whole-person impairment with the factors of the guides on which the manual is based (90% from hand to upper limb and 60% from upper limb to whole person) [23], which reproduce the manual’s example of an index amputation at the distal interphalangeal joint with 5% whole-person impairment. Twenty per cent was added for the dominant hand, the result was weighted at 50% as the manual specifies, and 5 points were added for the work role and other occupational areas (range 0 to 10). After a surviving replant, residual impairment was assumed to be half that after revision amputation (range 30% to 80%), because of stiffness and sensory loss. Compensation followed the official table: 2 months of income for a 5% loss and half a month more for each additional point [19]. With these assumptions, loss of work capacity was 8.8%, 11.4%, 14.5% and 16.9% after revision amputation and 6.9%, 8.2%, 9.8% and 11.1% after a surviving replant in the four patterns (S3 Table shows each step). With the same method, complete loss of the thumb at the metacarpophalangeal joint corresponds to 40% hand impairment, 36% upper limb impairment and 21.6% whole-person impairment (25.0% for the dominant hand), and to a loss of work capacity of 17.5% for the dominant hand and 15.8% for the non-dominant hand (S3 Table). Scenarios varied the fingers involved, the amputation level and hand dominance.

### Analysis

Costs and QALYs were discounted at 5% a year [9]. The incremental cost-effectiveness ratio and the net monetary benefit of replantation were calculated for each injury pattern. The threshold of 17 million COP at 2019 prices [7] was multiplied by the cumulative consumer price index for 2020–2025 (1.467) and by the 2026 indexation of the Basic Value Unit (1.048), giving 26.1 million COP. The consumer price index brings the 2019 value to December 2025, and the Basic Value Unit indexation brings it to the 2026 price year of the costs, so that costs and threshold share the same prices. This update assumes that the opportunity cost of the health system rises with prices, which is uncertain. Results were therefore also reported with the unadjusted value as a historical reference, with an update by consumer prices only (24.9 million COP) and with one and three times the 2025 gross domestic product (GDP) per capita of 34.9 million COP. These GDP-based values are conventional benchmarks rather than estimates of opportunity cost.

### Uncertainty and value of information

In the deterministic analysis, each parameter was varied over its 95% confidence interval or a plausible range. In the probabilistic analysis, 10,000 Monte Carlo simulations were run with beta distributions for probabilities and utilities, gamma distributions for costs, lognormal distributions for days off work and a uniform distribution for the work-role component [24]; results with 5,000 simulations were compared to confirm convergence. The utilities of each strategy were sampled independently because they come from different groups of patients; because they may still share systematic uncertainty, correlations of 0.25, 0.5 and 0.75 were introduced with a Gaussian copula. The expected value of perfect information and of perfect partial information for four groups of parameters were estimated per patient and per 1,000 patients with a regression-based method [25], and their stability was checked with a second set of 10,000 simulations. The 1,000 patients are an illustrative population, because the annual number of replantable amputations in Colombia is unknown; population values scale linearly with the number of patients affected over the time the decision applies. Scenario analyses varied the perspective, discount rate, age, horizon (5, 10 and 20 years), replant survival, unit costs and contractual tariffs, length of stay, hand therapy after revision amputation, the size of the utility gain (reduced by 25%, 50% and 75%), its duration (declining linearly to zero at 10, 20 or 30 years) and the assumptions on loss of work capacity. For transfer, the minimum proportion of patients arriving in time at which transfer became cost-effective was calculated for transfer costs of 0.5, 1, 3, 5 and 10 million COP, to cover ground and air transport. Because transfer within a city differs from transfer from a remote region, we also modelled a transfer within the same city and a transfer from the capital of the most remote department in each region of the country to the nearest city assumed to have a hand microsurgery centre (S8 Table): La Guajira (Riohacha) to Barranquilla by road in the north, Chocó (Quibdó) to Medellín by air in the west, Vichada (Puerto Carreño) to Bogotá by air in the east and Amazonas (Leticia), which has no road connection with the rest of the country, to Bogotá by air in the south. Road transfers were costed with the billing tariffs of a tertiary clinic in Bogotá, obtained for this study in December 2026: 180,000 COP per transfer within the city, 80,000 COP per hour with the patient on a stretcher (waiting to be seen) and 7,500 COP per kilometre outside the city. Because the interhospital transport phase in Bogotá lasts 18.7 minutes on average and 33.5 minutes at the 90th percentile [26], the average urban transfer was costed with one billed hour, at 260,000 COP. By road, kilometres and travel hours at 60 km/h were added, about 8,800 COP per kilometre, or about 0.9 million COP per 100 km. For comparison, the tariff of a public hospital, 0.55 tax value units (UVT) per kilometre, was converted with the 2025 UVT of 49,799 COP [27]. Air transfers were costed with the charge for an air transfer recorded in a public court file and with figures from the Leticia municipality (S9 Table). With these data, a transfer cost 0.26 million COP within the city; 2.3 million from Riohacha with the clinic tariff and 7.5 million with the public hospital tariff; and 9.6, 24.7 and 33.3 million by air from Quibdó, Puerto Carreño and Leticia, 9 to 128 times the urban transfer; the air cost was estimated with a linear relation with distance between the two air charges collected, and all costs were brought to 2026 prices in the same way as the threshold.

The proportion of patients arriving in time was not assumed. In Colombia there are no representative data on the time taken to accept a referral, the time to theatre at the referral centre or the time of an air transfer, and all of them depend on the availability of beds, ambulances and surgeons at each moment. For each route, we therefore calculated the cost-effectiveness ratio in the best case, in which every transferred patient arrives in time, and the minimum proportion that must arrive in time for transfer to be cost-effective; that proportion can be compared with the experience of each network. Both calculations used two values of replant survival, because the duration of ischaemia does change the result: 85.3% with 0 to 6 hours of warm ischaemia, the base case, and 80.6% with 6 to 12 hours, because in a meta-analysis the odds of survival were about 40% higher with 0 to 6 hours than with 6 to 12 hours [28]. In that meta-analysis, cold preservation of the part almost abolished the effect of time, so the 0 to 6 hour survival applies to a well-preserved part. Finally, the highest transfer cost justified by the proportion arriving in time was calculated.

### Validation

Model validation was documented with AdViSHE [29]. Technical verification followed TECH-VER [30] and included extreme-value tests: equal utilities or total replant failure gave zero incremental QALYs; transfer with certain timely arrival and no transfer cost reproduced replantation; without age adjustment, the QALY factor equalled the discounted annuity; and with no difference in impairment between strategies, the occupational risk insurer’s perspective reproduced the societal one (S7 Table). The base-case costs, QALYs and ratios for the three perspectives were recalculated from the published inputs with an independent script that does not use the model code; the results matched to within rounding.

## Results

### Base case

Replantation was more costly and more effective than revision amputation in all four injury patterns (Table 2). The incremental cost ranged from 9.1 to 11.6 million COP, but the QALY gain was three to five times larger after multiple-finger injuries (0.77 to 1.01) than after single-digit injuries (0.19 to 0.23). The incremental cost-effectiveness ratio was 11.5 million COP per QALY for multiple fingers with the thumb spared and 13.6 million for multiple fingers including the thumb, both below the threshold. It was 39.5 million for an isolated thumb and 55.2 million for a single finger, both above the threshold. The 95% credible intervals of incremental QALYs included zero in every pattern (Table 2). Without age adjustment of utilities, the ratios were about 5% lower (Table 3).

**Table 2.** Base-case results from the healthcare payer perspective (discounted).

| **Injury pattern** | **Cost, revision amputation** | **Cost, replantation** | **QALYs, revision amputation** | **QALYs, replantation** | **Incremental cost (95% CrI)** | **Incremental QALYs (95% CrI)** | **ICER** | **Net monetary benefit (95% CrI)** | **Probability cost-effective, %** |
|---|---|---|---|---|---|---|---|---|---|
| Single finger | 3.32 | 13.76 | 13.38 | 13.57 | 10.44 (5.9 to 16.7) | 0.19 (−0.43 to 0.84) | 55.2 | −5.49 (−22.8 to 12.1) | 27 |
| Isolated thumb | 4.69 | 13.76 | 13.00 | 13.23 | 9.07 (5.1 to 14.6) | 0.23 (−0.62 to 1.08) | 39.5 | −3.07 (−25.7 to 19.6) | 40 |
| Multiple fingers, thumb spared | 5.50 | 17.13 | 11.61 | 12.62 | 11.63 (6.6 to 18.5) | 1.01 (−0.06 to 2.13) | 11.5 | 14.85 (−13.6 to 44.7) | 84 |
| Multiple fingers including the thumb | 6.67 | 17.13 | 11.73 | 12.50 | 10.46 (5.9 to 16.7) | 0.77 (−1.30 to 3.14) | 13.6 | 9.67 (−44.7 to 71.3) | 61 |

Costs, incremental costs and net monetary benefit in million Colombian pesos at 2026 prices; ICER in million pesos per QALY. Net monetary benefit at a threshold of 26.1 million pesos per QALY; positive values favour replantation. Utilities adjusted for age. Credible intervals (CrI) are the 2.5th and 97.5th percentiles of 10,000 Monte Carlo simulations. ICER: incremental cost-effectiveness ratio; QALY: quality-adjusted life year.

**Table 3.** Incremental cost-effectiveness ratio of replantation in scenario analyses (million Colombian pesos per QALY).

| **Scenario** | **Single finger** | **Isolated thumb** | **Multiple fingers, thumb spared** | **Multiple fingers including the thumb** |
|---|---|---|---|---|
| Base case | 55.2 | 39.5 | 11.5 | 13.6 |
| Occupational risk insurer perspective | 70.5 | 48.9 | 12.1 | 14.5 |
| Societal perspective | 78.4 | 58.7 | 15.8 | 19.3 |
| No age adjustment of utility | 52.3 | 37.4 | 10.9 | 12.9 |
| Discount rate 0% | 25.6 | 18.3 | 5.3 | 6.3 |
| Discount rate 3% | 42.0 | 30.1 | 8.7 | 10.3 |
| Discount rate 12% | 109.9 | 78.7 | 22.9 | 27.1 |
| Age 25 years | 49.8 | 35.7 | 10.4 | 12.3 |
| Age 46.7 years (FRANCHISE mean) | 59.7 | 42.7 | 12.4 | 14.7 |
| Age 60 years | 80.8 | 57.8 | 16.8 | 19.9 |
| Horizon of 5 years | 203.5 | 145.7 | 42.3 | 50.1 |
| Horizon of 10 years | 115.0 | 82.3 | 23.9 | 28.3 |
| Horizon of 20 years | 72.3 | 51.8 | 15.0 | 17.8 |
| Replant survival 80% | 59.0 | 42.2 | 12.3 | 14.6 |
| Replant survival 70% | 67.7 | 48.5 | 14.2 | 16.8 |
| Replant survival 65% | 73.1 | 52.4 | 15.3 | 18.1 |
| Unit costs +50% | 82.8 | 59.3 | 17.2 | 20.4 |
| Contractual tariffs 20% below schedule | 44.1 | 31.6 | 9.2 | 10.9 |
| Contractual tariffs 30% below schedule | 38.6 | 27.7 | 8.0 | 9.5 |
| Replantation stay of 8 days | 63.2 | 46.1 | 13.0 | 15.5 |
| At least 25 therapy sessions after revision amputation | 47.5 | 39.1 | 11.5 | 13.6 |
| Utility gain reduced by 25% | 73.6 | 52.7 | 15.3 | 18.1 |
| Utility gain halved | 110.4 | 79.0 | 23.0 | 27.2 |
| Utility gain reduced by 75% | 220.7 | 158.0 | 45.9 | 54.3 |
| Utility gain declining linearly to zero at 10 years | 211.7 | 151.6 | 44.1 | 52.1 |
| Utility gain declining linearly to zero at 20 years | 123.4 | 88.3 | 25.7 | 30.4 |
| Utility gain declining linearly to zero at 30 years | 94.8 | 67.8 | 19.7 | 23.3 |
| Insurer: income base of 2 minimum wages | 85.9 | 58.3 | 12.8 | 15.3 |
| Insurer: residual impairment after replantation 30% | 70.5 | 42.4 | 10.7 | 11.5 |
| Insurer: residual impairment after replantation 80% | 78.4 | 55.4 | 14.3 | 17.4 |
| Insurer: work role 0 points | 78.4 | 42.4 | 9.9 | 14.5 |

The threshold is 26.1 million pesos per QALY. Healthcare payer perspective unless stated. With a work role of 10 points, the insurer's results did not change. Further scenarios are in S5 Table. QALY: quality-adjusted life year.

### Occupational risk insurer and societal perspectives

For the occupational risk insurer, a surviving replant reduced expected disability compensation by 1.5 to 3.7 million COP depending on the pattern, but the 70 additional days of sick leave cost about 4.1 million. The ratios were therefore 12.1 and 14.5 million COP per QALY for multiple fingers with the thumb spared and with it included, and 48.9 and 70.5 million for an isolated thumb and a single finger, between those of the healthcare and societal perspectives. The probability that replantation was cost-effective was 83%, 62%, 34% and 18%, respectively. The conclusions held when the income base, residual impairment and work-role component were varied (Table 3). From the societal perspective, the ratios increased to 15.8, 19.3, 58.7 and 78.4 million COP per QALY for multiple fingers with the thumb spared, multiple fingers including the thumb, an isolated thumb and a single finger.

### Loss of the thumb

Complete loss of the thumb, at the metacarpophalangeal joint, meant 40% hand impairment, 36% upper extremity impairment and 21.6% whole-person impairment (25.0% for the dominant hand). This corresponded to a loss of work capacity of 17.5% for the dominant hand and 15.8% for the non-dominant hand, between 12.5% and 22.5% depending on the work role, and to 8 months of compensation. Losing the thumb alone therefore left a greater loss of work capacity than losing two and a half fingers (14.5%) and twice that of losing one finger (8.8%). A surviving replant reduced it to 11.4% and 5 months of compensation, and the insurer’s ratio fell to 39.2 million COP per QALY (S3 and S5 Tables).

### Deterministic and scenario analyses

The utilities after replantation and after revision amputation were the most influential parameters, followed by the discount rate, unit costs and age (Fig 2). For single-finger and isolated-thumb injuries, replantation became cost-effective only if its utility exceeded that of revision amputation by at least 0.030 and 0.026, compared with differences of 0.014 and 0.017 in FRANCHISE. For multiple-finger injuries, the observed differences of 0.075 and 0.057 were 2.3 and 1.9 times those required (0.033 and 0.030). Multiple-finger replantation remained cost-effective even if survival fell to 39% with the thumb spared and 46% with it included; with 65% survival, the ratios were 15.3 and 18.1 million COP per QALY. No survival made single-finger or isolated-thumb replantation cost-effective. With a 20-year horizon, both multiple-finger patterns remained below the threshold; with 10 years, only multiple fingers with the thumb spared did (23.9 million, compared with 28.3 million with the thumb included), and with 5 years, neither did. The ratio for multiple fingers including the thumb slightly exceeded the threshold with a 12% discount rate (27.1 million) or with the utility gain halved to allow for selection of better cases for replantation (27.2 million), whereas that for multiple fingers with the thumb spared remained below it (Table 3). A gradual loss of benefit was more demanding: if the utility gain declined linearly to zero, multiple-finger replantation remained cost-effective only if the gain lasted at least 20 years with the thumb spared and 25 years with it included. Replantation remained cost-effective if the gain was up to 56% (thumb spared) or 48% (thumb included) smaller than in FRANCHISE; with a 75% reduction, neither pattern was cost-effective. Changing the fingers involved, the amputation level or hand dominance changed the insurer’s ratios by less than 2 million COP for multiple fingers (S5 Table). With contractual tariffs 20% or 30% below the schedule, the ratios fell, but those for an isolated thumb (31.6 and 27.7 million) and a single finger (44.1 and 38.6 million) remained above the threshold. Single-finger and isolated-thumb replantation became cost-effective only without discounting.

**Fig 2.**
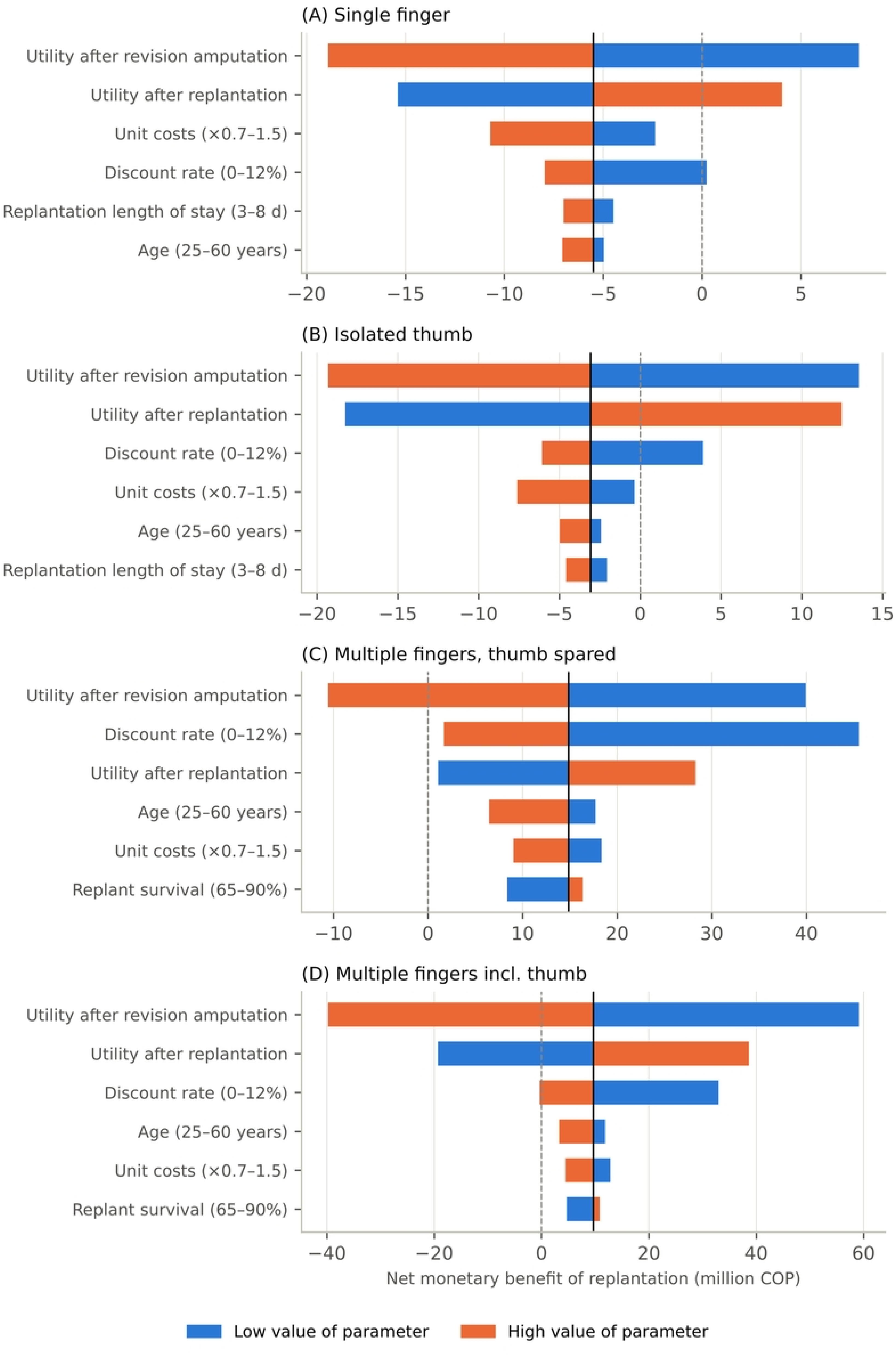
One-way sensitivity analyses of the net monetary benefit of replantation versus revision amputation at the threshold: (A) single finger; (B) isolated thumb; (C) multiple fingers, thumb spared; (D) multiple fingers including the thumb. Values right of the dashed line favour replantation.

### Probabilistic analysis

The probability that replantation was cost-effective at the threshold was 84% for multiple fingers with the thumb spared, 61% for multiple fingers including the thumb, 40% for an isolated thumb and 27% for a single finger (Figs 3 and 4). These probabilities differed by less than 2 percentage points between 5,000 and 10,000 simulations. With correlations of 0.25 to 0.75 between utilities, they ranged from 87% to 94%, 62% to 69%, 39% to 32% and 25% to 15%, respectively. Multiple-finger replantation was cost-effective at every threshold from 17.0 to 104.7 million COP, whereas single-finger and isolated-thumb replantation became cost-effective only at three times GDP per capita (S5 Table).

**Fig 3.**
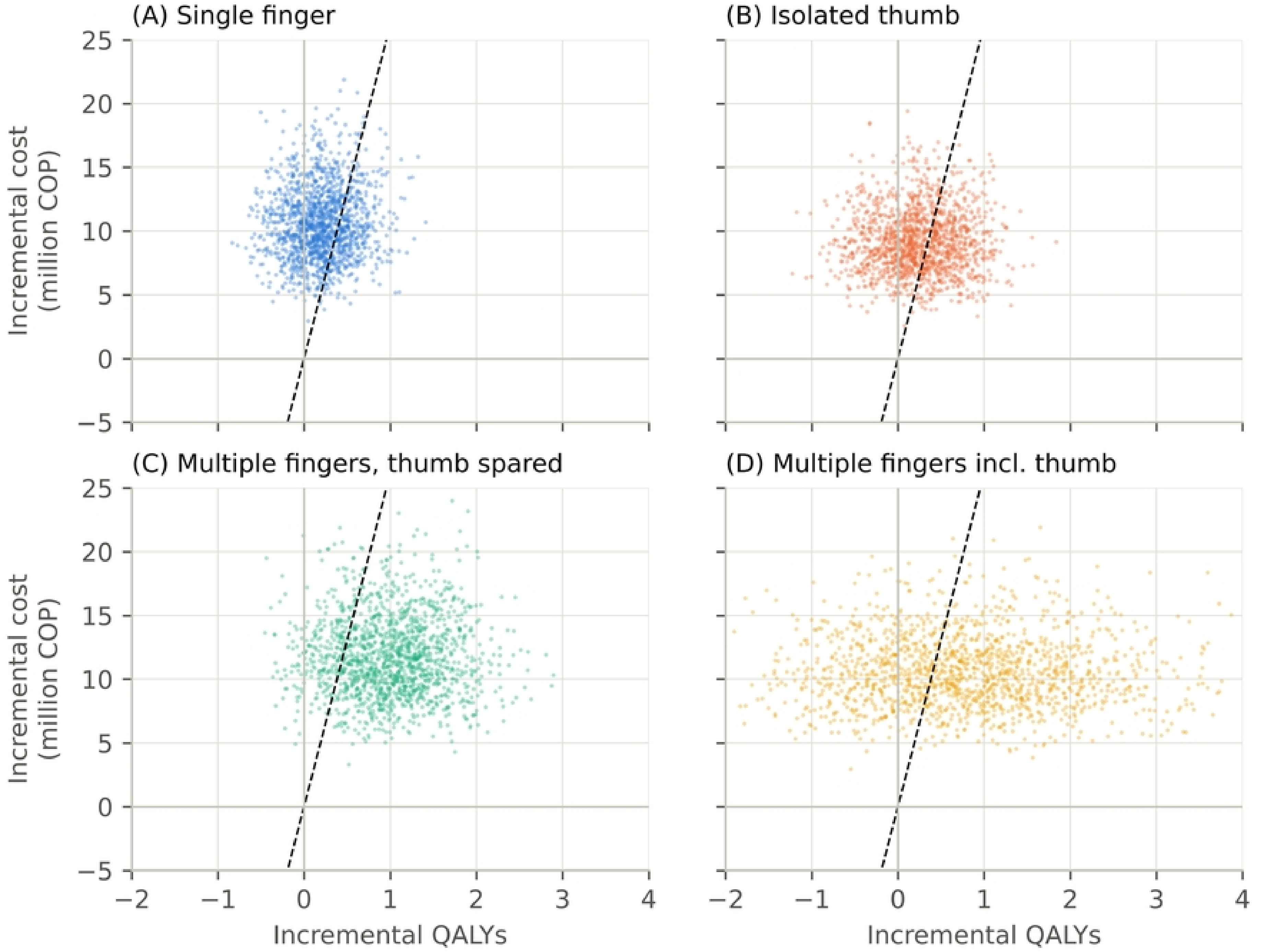
Cost-effectiveness planes by injury pattern, showing 1,500 of 10,000 Monte Carlo simulations. The dashed line is the threshold of 26.1 million Colombian pesos per quality-adjusted life year.

**Fig 4.**
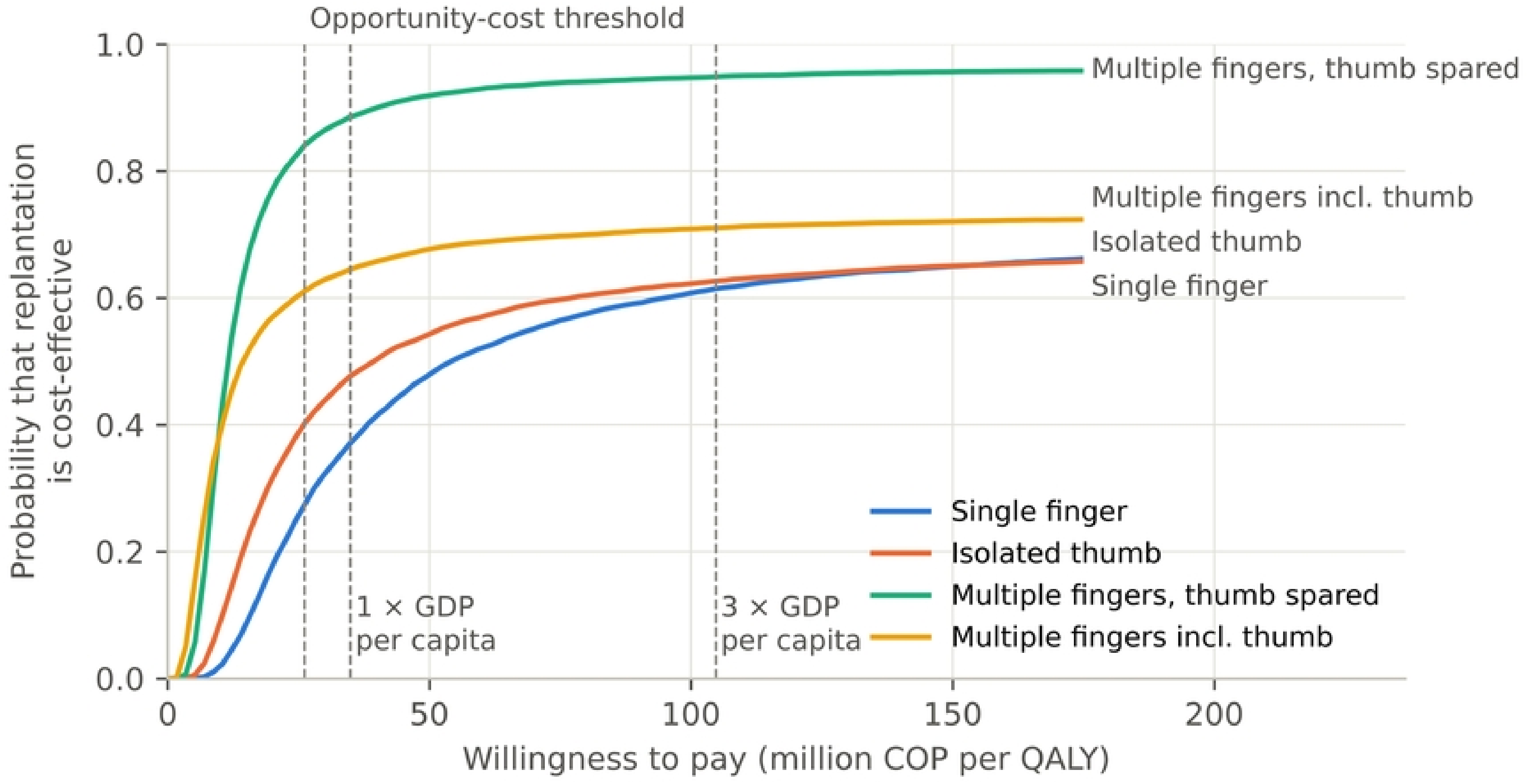
Cost-effectiveness acceptability curves for replantation compared with revision amputation by injury pattern. Vertical lines mark the opportunity-cost threshold and one and three times gross domestic product per capita.

### Transfer

For patients presenting to a hospital without microsurgery, transfer was cost-effective for multiple-finger injuries if at least 7% (thumb spared) or 10% (thumb included) of transferred patients arrived in time. These are thresholds of the model, not acceptable access rates, and they rose with the cost of transfer: to 20% and 31% with a transfer cost of 3 million COP, and to 34% and 52% with 5 million COP. With 10 million COP, transfer remained cost-effective only with the thumb spared and only if 67% arrived in time. For single-finger and isolated-thumb injuries, transfer was not cost-effective even if every patient arrived in time, because replantation itself was not.

Geography changed the result (Fig 5; S8 Table). An urban transfer of 0.26 million COP cost less than 2% of the cost of replantation, whereas taking the patient to another city cost 9 times more by road from Riohacha and 37 to 128 times more by air. For multiple-finger injuries, if every transferred patient arrived in time with 0 to 6 hours of ischaemia, transfer was cost-effective within the same city, with ratios of 11.7 million COP per QALY with the thumb spared and 13.9 million with the thumb included, and from La Guajira by road: 13.8 and 16.6 million with the clinic tariff, and 18.9 and 23.4 million with the public hospital tariff. Within the city, it was enough for 2% or 3% of transferred patients to arrive in time; from La Guajira, 16% (thumb spared) or 24% (thumb included) with the clinic tariff and 51% or 78% with the public hospital tariff. With the clinic tariff, the cost of road transfer would have exceeded the benefit of a multiple-finger replantation only beyond 1,682 km (thumb spared) and 1,094 km (thumb included), even if every patient arrived in time: by road, what limits transfer is ischaemia time, not the cost of the ambulance. From Chocó, the short flight to Medellín was cost-effective with the thumb spared (20.9 million) if at least 64% arrived in time, and reached the threshold with the thumb included (26.0 million), where 99% had to arrive in time. From Vichada (35.9 and 45.7 million) and Amazonas (44.3 and 56.8 million), air transfer was not cost-effective for any pattern, even if every patient arrived in time, because the aircraft cost more than the net monetary benefit of a multiple-finger replantation (14.9 million with the thumb spared and 9.7 million with the thumb included). With 6 to 12 hours of ischaemia, the ratios rose by 0.7 to 3.4 million, the minimum proportions increased (for example, from 64% to 72% from Chocó with the thumb spared) and transfer from Chocó with the thumb included was no longer cost-effective. For an isolated thumb, even if every patient arrived in time, the utility gain needed for transfer to be cost-effective was 0.026 within the city, 0.032 to 0.047 from La Guajira, 0.053 from Chocó, 0.096 from Vichada and 0.120 from Amazonas, compared with 0.017 in FRANCHISE.

**Fig 5.**
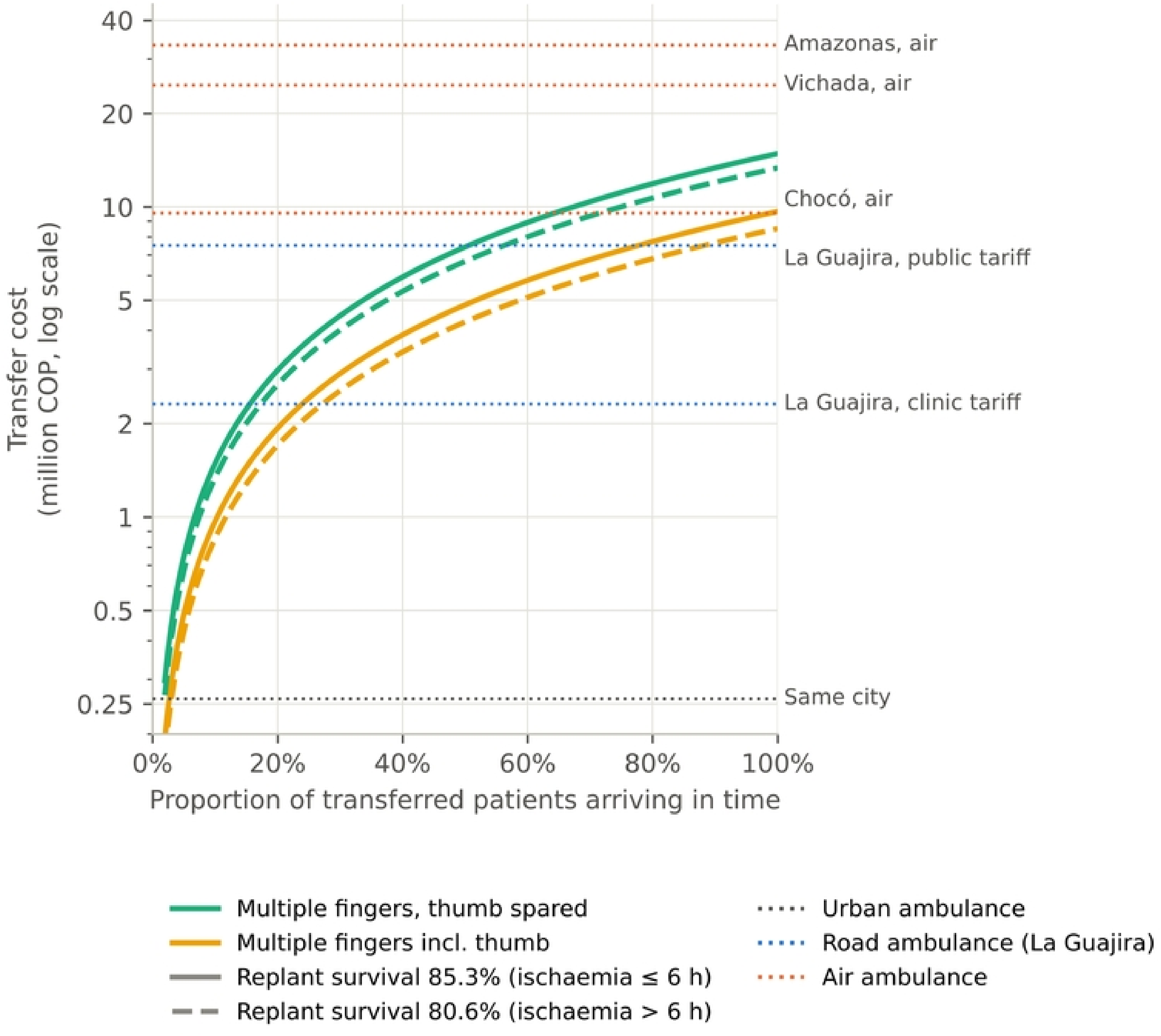
Highest transfer cost justified by the proportion of patients arriving in time, for multiple-finger injuries. Below each curve, transfer is cost-effective. Dotted lines show the transfer cost of each scenario; where they cross a curve is the minimum proportion of transferred patients that must arrive in time. Solid line: replant survival of 85.3% (0 to 6 hours of warm ischaemia); dashed line: 80.6% (6 to 12 hours).

### Value of information

The expected value of perfect information was 1.2 to 7.5 million COP per patient, highest for multiple fingers including the thumb and for an isolated thumb. For 1,000 patients, it was 1.2 to 7.5 billion COP. Uncertainty about utilities accounted for more than 90% of this value in every pattern, whereas survival, complication and cost parameters contributed almost nothing. Estimates differed by less than 8% between two independent sets of simulations (S6 Table).

## Discussion

In Colombia, replantation of multiple fingers is cost-effective compared with revision amputation, whereas replantation of a single finger or an isolated thumb is not. For multiple fingers, the result held across perspectives, thresholds from 17 to 105 million COP, unit costs and replant survival down to 39% with the thumb spared and 46% with it included. It depended instead on the utility gain, which had to be no more than about half smaller than in FRANCHISE and to last at least 20 to 25 years. Single-finger and isolated-thumb replantation exceeded the threshold in every scenario except no discounting and a threshold of three times GDP per capita. To our knowledge, this is the first economic evaluation of digital replantation in a middle-income country and the first to include access to microsurgery and the costs of the occupational risk system.

Thumb preservation should be a priority, and the economic result for an isolated thumb should not be used to deny its replantation. The thumb accounts for 40% of hand function in the national rating manual [2]: without it, opposition and pinch are lost, and its complete loss amounts to 21.6% whole-person impairment and a loss of work capacity of 17.5%, more than losing two and a half fingers and twice that of a single finger. A surviving replant reduces that loss to 11.4%. Patient-reported outcomes favour its replantation more clearly than for a single finger [3]. In FRANCHISE, however, the utility gain after thumb replantation was only 0.017, whereas a gain of 0.026 would have made it cost-effective: the gap is only 0.009 utility points. Generic utility instruments are insensitive to hand function: after cubital tunnel release, the EQ-5D detected no change despite clinically relevant relief of hand symptoms [31]. Our isolated-thumb result therefore probably reflects the limits of the instrument more than a lack of benefit, and the thumb had the second highest expected value of information. Thumb replantation should be attempted whenever technically feasible, regardless of its cost-effectiveness ratio; for an amputated thumb, transfer to a microsurgery centre should be decided on clinical rather than efficiency grounds, and measuring hand-specific utilities after thumb injuries is a research priority.

Our results agree with the American evaluations that the value of replantation depends on the injury pattern [1,6]. Absolute ratios are not comparable across countries, but ratios relative to each threshold are. For multiple fingers with the thumb spared, the ratio was 0.44 times the Colombian threshold, compared with 0.18 times the 100,000-dollar threshold used by Yoon et al. [1]. For a single finger, it was twice the Colombian threshold, compared with roughly equal to the American one. The lower Colombian threshold therefore outweighs the lower cost of care, and a decision that is borderline in the USA becomes unfavourable in Colombia. The occupational risk insurer’s perspective adds a cost specific to the Colombian system. A surviving replant reduces compensation for loss of work capacity, but not enough to offset the additional days of sick leave, which the insurer pays at 100% of income. For the insurer, multiple-finger replantation is therefore almost as efficient as for the health system, and single-finger replantation is less so. These results depend on assumptions about residual impairment and work role, which should be checked against real disability ratings, although changing the fingers involved and the amputation level had little effect.

Two assumptions deserve particular scrutiny. First, the utilities were transferred from patients in the USA and Asia. The utility gain reflects preserved digits and hand function, but the value people place on that function may differ between countries, particularly among manual workers. No Latin American utilities exist, so we treated the gain as uncertain and showed that the multiple-finger result survives a reduction of about half. Second, FRANCHISE measured utilities at least 1 year after surgery, and the lifetime model assumes that the difference persists. No study has measured utilities repeatedly after replantation. Long-term cohorts report satisfactory function and low disability years after surgery: after transmetacarpal replantation at a mean of 9 years [32], and after replantation in southern Sweden in patients injured between 1994 and 2008 [16], but none covers the 20 to 25 years required. Cold intolerance, stiffness and arthritis could erode the benefit of a replant, and adaptation could narrow the gap after revision amputation. If the gain declined linearly to zero, multiple-finger replantation remained cost-effective only if the gain lasted at least 20 to 25 years. The lifetime results should therefore be read as conditional on a durable benefit, not as an observed outcome.

The transfer analysis has a practical implication. For multiple-finger injuries with ground transfer, transfer remained cost-effective even if only one in ten patients arrived in time, because transfer is cheap compared with the QALYs gained by a successful replantation; with air transport, a much higher proportion had to arrive in time. Geography changes this conclusion. Transfer within a city or by road from La Guajira with the tariff of a tertiary clinic was cost-effective for multiple-finger injuries even if only a minority of transferred patients arrived in time. Within a city, the ambulance costs less than one night in hospital, and by road its cost does not limit transfer at any distance in the country: the limit is ischaemia time. With the public hospital tariff or a short flight, such as Quibdó to Medellín, most patients must arrive in time, which cannot be taken for granted in Colombia: acceptance of a referral depends on the availability of beds and specialists, and the only published times come from urban high-complexity networks [33,34] that do not represent remote regions. From Vichada and Amazonas, air transfer was not cost-effective even in the best case, because an aircraft costing 25 to 33 million COP costs more than the benefit of a multiple-finger replantation. Cold preservation of the part from first contact reduces the effect of time on survival [28], and traditional ischaemia limits rest on weak evidence [35]; every patient with a digital amputation should therefore be prioritised at whichever institution they reach. In the USA, transfer for replantation did not increase failure and was associated with lower costs [36]. Regional referral networks for microsurgery may therefore be efficient for these injuries, but this is a hypothesis for health policy rather than evidence to design a network: transfer probabilities and costs were assumed, and the model does not address logistic feasibility, administrative authorisation, the availability of microsurgeons or the capacity of receiving centres. That multiple-finger replantation remained cost-effective with survival below 50% suggests that this conclusion does not depend on the results of high-volume centres.

This is an economic analysis, and its results should be read as a tool for planning resources, not as a rule for deciding for each patient. A digital amputation is not reduced to quality-adjusted life years: it affects a person’s work, body image, family life and identity, and generic instruments do not directly assess body image or the psychological trauma of amputation [1]. The FRANCHISE authors themselves cautioned that cost-effectiveness should not be the sole basis of clinical decision-making [1]. The decision should therefore remain humanised: listening to the patient’s preferences, occupation and cultural context, explaining the alternatives and deciding together. The same applies to remote regions: that air transfer is not cost-effective describes its opportunity cost for the system, not the value of an individual patient’s hand. In the USA, the probability of receiving a replantation was higher in higher-income areas [37], and in Colombia geographic barriers could widen that gap. Funding transfer from these regions is a decision about equity and, for the thumb, a clinical decision. Equity-informative cost-effectiveness analysis can quantify this trade-off between efficiency and fairness [38] and is a natural next step for this work.

This study has limitations. The clinical evidence comes from retrospective cohorts with low or very low certainty [3], and replantation is usually offered to patients with a better prognosis. Halving the utility gain to reflect this bias brought the ratio for multiple fingers including the thumb just above the threshold, which shows that this conclusion depends on the true size of the gain. The utilities were measured in American and Asian patients and may not reflect Colombian preferences, and the age adjustment used a British function. The four injury patterns follow FRANCHISE because utilities exist only for these groups; they do not capture the heterogeneity of level, digits involved, associated injuries or rehabilitation. A common replant survival was applied to all patterns, although survival varies with mechanism, level, ischaemia time and centre experience. The single-finger group combines amputations distal and proximal to the flexor digitorum superficialis insertion, whose indications and outcomes differ [4], and amputations distal to the distal interphalangeal joint were outside the scope of the model. Resource use was taken from the literature rather than from Colombian billing records, although costs mattered much less than utilities. Loss of work capacity was estimated from the rating manual rather than from real ratings. The proportion of patients arriving in time could not be measured, because there are no representative Colombian data on referral, care and travel times; the best case and the minimum proportions needed are therefore reported. Transfer costs came from the tariffs of a single clinic and from non-academic public sources, and the availability of hand microsurgery in the destination cities needs to be verified. No analysis plan was registered. Several scenario analyses were added after review of the manuscript; all are reported, including those that made the conclusion more restrictive. The results do not apply to children or to blast injuries.

The value-of-information analysis gives a clear direction for research. More than 90% of the decision uncertainty comes from utilities, so a Latin American study measuring EQ-5D after replantation and revision amputation, by injury pattern and amputation level, would be more useful than further studies of survival or costs.

## Conclusions

In a middle-income country with a threshold below one times GDP per capita, replantation of multiple fingers is cost-effective for both the health system and the occupational risk insurer, provided that its functional benefit is durable. These findings support offering replantation of multiple fingers when the part is replantable and organising urban, road and short-flight transfer from hospitals without microsurgery; from distant regions with air access only, such as Vichada or Amazonas, transfer for replantation is not cost-effective, and funding it is a decision about equity rather than efficiency; the decision for an individual patient also depends on the injury, the patient’s occupation and preferences, and surgical expertise.

Replantation of a single finger is not cost-effective at current thresholds, so its funding cannot rest on efficiency alone. Replantation of an isolated thumb was not cost-effective either, but this result rests on a generic utility instrument that underestimates the value of the thumb. Thumb preservation should be a clinical priority: its complete loss amounts to a loss of work capacity of 17.5%, more than losing two and a half fingers, and its replantation should be attempted whenever technically feasible while hand-specific utilities are measured in Latin American patients. This analysis informs resource planning, but the decision for each patient should remain humane and shared.

## Data Availability

All data underlying the findings are within the manuscript and its Supporting Information files. This model-based economic evaluation generated no new patient data all model inputs come from published studies, public tariffs and national regulations, which are cited and listed in Table 1 and S2–S9 Tables. The model code, the independent audit script and all results are openly available in Zenodo under an MIT licence at https://doi.org/10.5281/zenodo.25259856.

## Supporting information

**S1 Table. CHEERS 2022 checklist.**

**S2 Table. Construction of unit costs (Colombian pesos, 2026).**

**S3 Table. Calculation of loss of work capacity and compensation by injury pattern.**

**S4 Table. Parameters of the probability distributions in the probabilistic analysis.**

**S5 Table. Additional sensitivity analyses: incremental cost-effectiveness ratio (million COP per QALY) or probability that replantation is cost-effective.**

**S6 Table. Expected value of perfect information (EVPI) and of partial perfect information (EVPPI), million COP, at the threshold of 26.1 million COP per QALY.**

**S7 Table. Model verification.**

**S8 Table. Transfer from hospitals without microsurgery by geographic scenario.**

**S9 Table. Transfer data collected from non-academic sources.**

